# Diagnostic accuracy of Xpert CT/NG test for detection of *Chlamydia trachomatis* and *Neisseria gonorrhoeae* in neonatal eye and nasopharyngeal swabs: prospective cohort study in Papua New Guinea

**DOI:** 10.64898/2026.12.11.26370118

**Authors:** Lydia Braunack-Mayer, Michaela A Riddell, Alice Mengi, Lisa M Vallely, Steven G Badman, Mitchell Starr, Claire Descombes, Handan Wand, Ben D Spycher, Rebecca Guy, David M Whiley, Moses Laman, William S Pomat, Andrew J Vallely, Nicola Low, the WANTAIM investigators

**Author notes:** **Correspondence to:** Prof. Nicola Low, Institute of Social and Preventive Medicine, University of Bern, Mittelstrasse 43, 3012 Bern, Switzerland.

## Abstract

**Background:** *Chlamydia trachomatis* and *Neisseria gonorrhoeae* can be transmitted from mother to child during birth, causing neonatal conjunctivitis; *C. trachomatis* also causes pneumonia. The Xpert^®^ CT/NG test can be used in settings with limited laboratory infrastructure. We compared Xpert CT/NG with laboratory PCR (cobas^®^ CT/NG) on conjunctival and nasopharyngeal specimens.

**Methods:** The study was nested within a cluster-randomized trial in Papua New Guinea (ISRCTN37134032). At scheduled visits, 1-2 (visit 1) and 4-6 weeks (visit 2) after birth, we took two sets (left and right eye) of conjunctival swabs from newborns with conjunctivitis, and two nasopharyngeal swabs from all newborns. One set was tested with Xpert CT/NG (index test), and the other with cobas^®^ CT/NG (laboratory comparator). We report the agreement between the results of both tests.

**Results:** Among 2055 newborns, we analysed paired samples from: eye swabs for *C. trachomatis* (n=267) and *N. gonorrhoeae* (n=264) and from nasopharyngeal swabs for *C. trachomatis* (n=2445) and *N. gonorrhoeae* (n=2440). Percent positive agreement on eye swabs was 81.2% (53.7-94.2%) for *C. trachomatis* and 20.0% (2.1-74.3%) for *N. gonorrhoeae*. Positive agreement on nasopharyngeal swabs was 40.8% (29.5-53.1%) for *C. trachomatis* and 10.5% (2.7, 33.1) for *N. gonorrhoeae*. Cobas CT/NG cycle threshold values were >37 for discordant eye swabs. Xpert CT/NG identified 11/12 cases of *C. trachomatis* or *N. gonorrhoeae* conjunctivitis and 6/6 cases of *C. trachomatis*-positive pneumonia.

**Conclusions:** Evaluations of molecular tests to detect *C. trachomatis* and *N. gonorrhoeae* in neonatal samples would strengthen knowledge about neonatal consequences of sexually transmitted infections.

**summary of the article’s main point:** Among neonates in Papua New Guinea, percent positive agreement between GeneXpert CT/NG and cobas CT/NG to detect *Chlamydia trachomatis* and *Neisseria gonorrhoeae* in conjunctival and nasopharyngeal swabs was lower than expected; most cycle threshold values in discordant samples were high.

## Introduction

*Neisseria gonorrhoeae* and *Chlamydia trachomatis* were the first identified causes of ophthalmia neonatorum (neonatal conjunctivitis),^1–5^ which can lead to permanent vision loss if untreated. *C. trachomatis* can also cause neonatal pneumonia.^4–7^ *N. gonorrhoeae* and *C. trachomatis* are sexually transmitted infections (STIs), causing an estimated 211 million new infections worldwide in 2020.^8^ If present during pregnancy, both can be transmitted during birth. Prophylactic ocular antibiotic ointment at birth is recommended for prevention of neonatal conjunctivitis, but is not always available, is not always effective and does not prevent pneumonia.^9^ Mother-to-child transmission of these pathogens continues to cause morbidity in early life, particularly in low-resource settings where STI prevalence is high but access to prevention, diagnosis and treatment are limited.

Nucleic acid amplification tests (NAAT) are recommended for detection of *C. trachomatis* and *N. gonorrhoeae* in adults.^10^ They are also increasingly used to study the causes of conjunctivitis and respiratory symptoms among infants in high-income countries.^11–14^. GeneXpert^®^ (Cepheid; Sunnyvale, CA, USA) is a cartridge-based PCR system, which requires limited laboratory capacity and training and has been used for research about *C. trachomatis* and *N. gonorrhoeae* in infants in South Africa^15^ and Botswana.^16^ Diagnostic evaluations of the Xpert CT/NG test for neonatal eye and nasopharyngeal swabs are limited, however. We found three publications about children being investigated for trachoma in Tanzania. Researchers reported 100% sensitivity and 95% specificity for detection of *C. trachomatis* infection in children <9 years, compared with Roche Amplicor (Roche Diagnostics, Rotkreuz, Switzerland)^17^ and high accuracy in pooled samples from children <5 years, compared with Aptima Combo 2 (Hologic Inc., Marlborough MA, USA).^18,19^ We found no studies in newborns comparing Xpert CT/NG with another NAAT for detection of *N. gonorrhoeae*, for detection of chlamydial or gonococcal conjunctivitis, or for use with nasopharyngeal swabs.

The performance of NAATs for neonatal sample types needs to be evaluated because of differences from adults in relevant anatomical sampling locations, potential differences in organism load, and challenges of sampling from newborns. NAATs have not received United States Food and Drug Administration (FDA) approval for use on samples from newborns.^14^ Based on the study investigating trachoma in children,^17^ we hypothesized that the results of Xpert CT/NG and an automated laboratory-based PCR would agree well. The objective of this study was to assess diagnostic performance of Xpert CT/NG in a field setting, compared with cobas CT/NG (Roche Diagnostics, Rotkreuz, Switzerland) performed in a research laboratory setting for detection of *C. trachomatis* and *N. gonorrhoeae* in newborns in a country with high STI prevalence and limited laboratory infrastructure.

## Methods

We report this study according to the Standards for Reporting Diagnostic Accuracy (STARD) 2015 statement (supplementary text 1).^20^

### Study design

We designed a prospective cohort study nested in the Women and Newborns Trial of Antenatal Intervention and Management (WANTAIM), a cluster randomized crossover trial of an antenatal STI screening intervention in two provinces in Papua New Guinea (PNG) (ISRCTN37134032).^21,22^ WANTAIM-neonatal was a planned sub-study,^22^ with approval from the PNG Medical Research Advisory Committee (reference MRAC.16.24), the Institutional Review Board of the PNG Institute of Medical Research (reference IRB.1608), the Human Research Ethics Committee of the University of New South Wales Sydney (reference HREC.16708), the Research Ethics Committee of the London School of Hygiene and Tropical Medicine (reference REC.12009) and the Canton of Bern Ethics Committee (reference 2021-01209).

### Study setting and population

WANTAIM-neonatal took place in five primary health care clinics and their catchment communities in Madang and East New Britain provinces, PNG. These clinics were randomly selected from the total of ten clinics in WANTAIM before enrolment started. We obtained written informed consent from pregnant women enrolled at their first antenatal visit who agreed to extended follow-up of their baby after the postnatal examination, which took place for all babies. Study staff scheduled two follow-up visits; visit 1, 1–2 weeks after birth and visit 2, 4–6 weeks after birth. The first birth was on October 21, 2017, and the last follow-up visit was on March 9, 2022. We included all babies born alive who survived until the scheduled visits.

### Procedures

Trained study staff conducted all visits and recorded information on paper case report forms, which were scanned electronically to a database (Oracle; Austin, TX, USA). At the postnatal examination, scheduled within 72 hours of birth, staff were instructed to take a single swab from the lower conjunctiva of each eye. They then applied eye ointment, following national recommendations, using routinely available antibiotics (oxytetracycline or chloramphenicol). The eye swabs were used in a study of mother-to-child transmission, which will be reported separately.

Community volunteers contacted women by mobile phone or visited them at home, to remind them of the dates of follow-up visits. At visit 1, scheduled 1–2 weeks after birth, study staff recorded health-related information and conducted a physical examination including the eyes and respiratory system, according to PNG guidelines.^23^ They recorded the presence or absence of purulent discharge, redness, swelling and teary or watery eyes. The study staff had received training to take samples from the lower conjunctiva (referred to as eye swabs) and collected swabs from babies with any of the four clinical signs in either eye. At visit 1, they also took eye swabs from a sub-sample of newborns without clinical signs, whose study identification numbers had been selected at random before the start of the trial, to assess the frequency of detection of *C. trachomatis* or *N. gonorrhoeae* among babies without conjunctivitis.^24^ Four samples were collected, two each from the left and right eye, using paediatric flocked swabs (Copan, Brescia, Italy). The first set of swabs (from the left and right eye) was placed into a single GeneXpert^®^ Swab Transport Reagent tube (Cepheid, Sunnyvale, CA, USA), the second set was placed into a cobas^®^ PCR Media tube (Roche Diagnostics, Rotkreuz, Switzerland); randomization of the order of the swabs was not feasible in the clinics where the study was conducted. From all babies, the study staff collected two nasopharyngeal samples, inserting a paediatric flocked swab up to 2 cm into the left nostril, and placed one swab each into an Xpert and a cobas PCR tube. All swabs were placed immediately into a cooler and transported by car at the end of the clinic day to the study laboratory. Staff recorded adverse events at each study visit.

At visit 2, scheduled 4–6 weeks after birth, study staff recorded health-related information and physical findings; they collected eye swabs only from newborns with signs of conjunctivitis and nasopharyngeal swabs from all newborns. Sample transport and storage were the same as for the first visit. The community volunteers followed up any baby with a positive result from an eye swab by GeneXpert at either visit and encouraged women to return to the clinic, where staff provided antibiotic treatment according to PNG national guidelines.^23^

### Microbiological analyses

The index test was Xpert CT/NG,^25^ performed on the GeneXpert IV system. The single laboratory comparator test was cobas CT/NG^26^, run on the cobas 6800 PCR system, which is used at St. Vincent’s Hospital, Sydney, Australia, the provider of laboratory services for research studies at the University of New South Wales. Both tests have US FDA clearance for detection of *C. trachomatis* and *N. gonorrhoeae* in adult urogenital and extragenital samples, but not for use on samples from children under 14 years.

Xpert CT/NG swabs were stored at 4°C until testing the next day at a study laboratory in Madang, Madang Province or Kokopo, East New Britain Province in PNG, according to the manufacturer’s instructions.^27^ Xpert CT/NG results were determined automatically by the system software as positive or negative. Tests reported with invalid, error, or no result were repeated with a new cartridge using the same GeneXpert® Swab Transport Reagent tube aliquot. Samples in cobas^®^ PCR Media were split into two aliquots and stored at -80°C in PNG. Samples were transported on dry ice by air in three instalments (January 2020, September 2020 and January 2022), first to the University of Queensland, Australia where they were stored at -80°C and then to St. Vincent’s Hospital, Sydney, Australia. Cobas CT/NG specimens were tested in accordance with the Roche cobas 6800 CT/NG manufacturer’s testing protocol.^26^ Results of batched runs were determined to be valid according to kit instructions and instrument software parameters and reported automatically. Paper records of results and validation were archived.

### Sample size

Expected precision of accuracy statistics was calculated before the study started, based on planned enrolment in the five study clinics and published data from children with suspected trachoma; sensitivity of Xpert CT/NG for *C. trachomatis* detection 35/35 (100%, 95% CI 90-100%).^17^ We used the lower confidence interval (CI) of 90% as the assumed percent agreement for positive and negative results on any sample type by cobas CT/NG. For the maximum number of 2321 newborns, with 90 positive samples, we calculated 95% CI for percent positive agreement 90.0% (81.9-91.3%) and percent negative agreement 90.0% (88.7-91.2%).^21^ The actual number of swabs available for analysis was reduced after a laboratory fire in Madang in October 2021, which destroyed an estimated 1231 stored samples and the computer on which GeneXpert cycle threshold values were stored.

### Statistical analysis

Statistical analyses of the comparison between Xpert CT/NG and cobas CT/NG followed a pre-specified plan (supplementary file 2). We included all paired swab results (Xpert CT/NG and cobas CT/NG from the same baby, pathogen and sample type) from both follow-up visits. We excluded missing or invalid results from either test. We described clinical characteristics among newborns and test positivity for each pathogen, sample and follow-up visit.

We first compared the results of Xpert CT/NG (index test) and cobas CT/NG (laboratory comparator). We analysed percent positive and negative agreement for detection of *C. trachomatis* and *N. gonorrhoeae* because there is no agreed gold standard NAAT and a single NAAT was insufficient as a reference standard for infection status.^28^ Each performance measure was estimated using an intercept-only logistic regression model fitted to the relevant subset of paired test results with 95% CIs calculated, using robust standard errors to account for repeated measurements within infants who were tested at both study visits. After seeing the initial results of analyses of agreement, we obtained archived records from samples with discordant results and described the amplification cycle threshold values. We were unable to retrieve values for GeneXpert samples because the computer with the GeneXpert results was destroyed. We also calculated exploratory diagnostic accuracy statistics for Xpert CT/NG detection of chlamydial or gonococcal conjunctivitis and of pneumonia with a positive nasal swab results for *C. trachomatis*, using the result from the single laboratory comparator test, cobas CT/NG, at the same visit.

## Results

At the five study clinics, 2208 women gave consent for their baby to be followed up. Of 2208 pregnancies and 2246 newborn babies, 2055 (93.1%) babies of 2025 mothers were examined at the immediate postnatal visit (Figure 1), comprising 1989 (96.8%) singleton births and 66 (3.2%) multiple births (30 sets of twins and 6 babies whose twin died very shortly after birth). Of these, 1979/2050 (96.5%, 5 missing values) newborns had documentation of receiving prophylactic eye ointment as part of routine care (with either oxytetracycline or chloramphenicol, depending on availability). Samples were tested in Sydney in 3 batches between October 2020 and July 2022. There were no indeterminate results.

**Figure 1.**
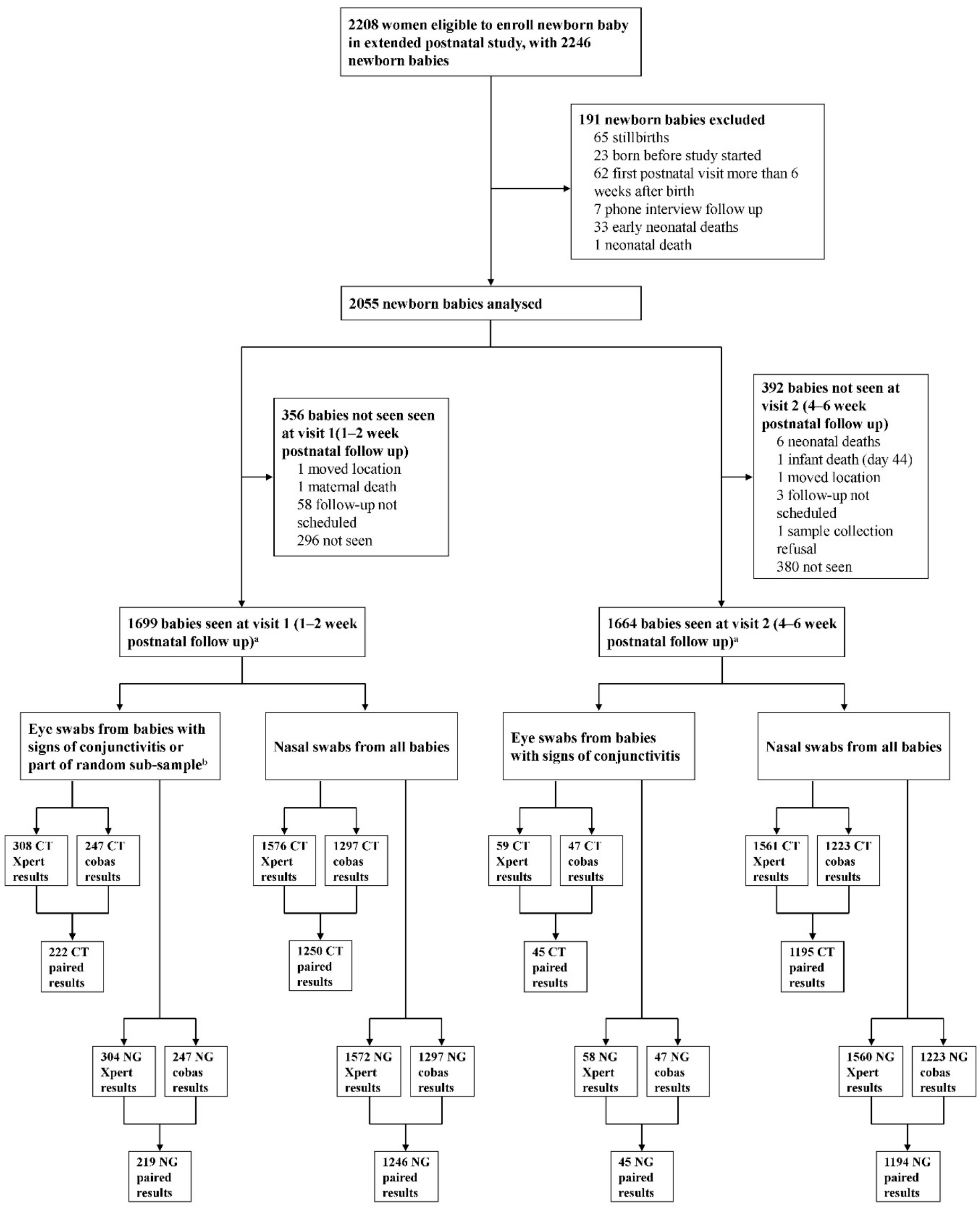
Participant flow in the study, according to study visit and sample type. ^a^ 1907 babies were present at either visit 1 or visit 2, 243 only at visit 1, 208 only at visit 2, and 1456 were present at both. ^b^ Random sub-sample refers to babies selected at random to have eye swabs taken at visit 1, regardless of whether or not they had clinical signs of conjunctivitis.

Among all newborns, 1907/2055 (92.8%) attended either visit 1 (1699/2055) or visit 2 (1664/2055); 133/1907 (7.0%) had neonatal conjunctivitis and 236/1907 (12.4%) had pneumonia of any severity (Table 1).

**Table 1.**
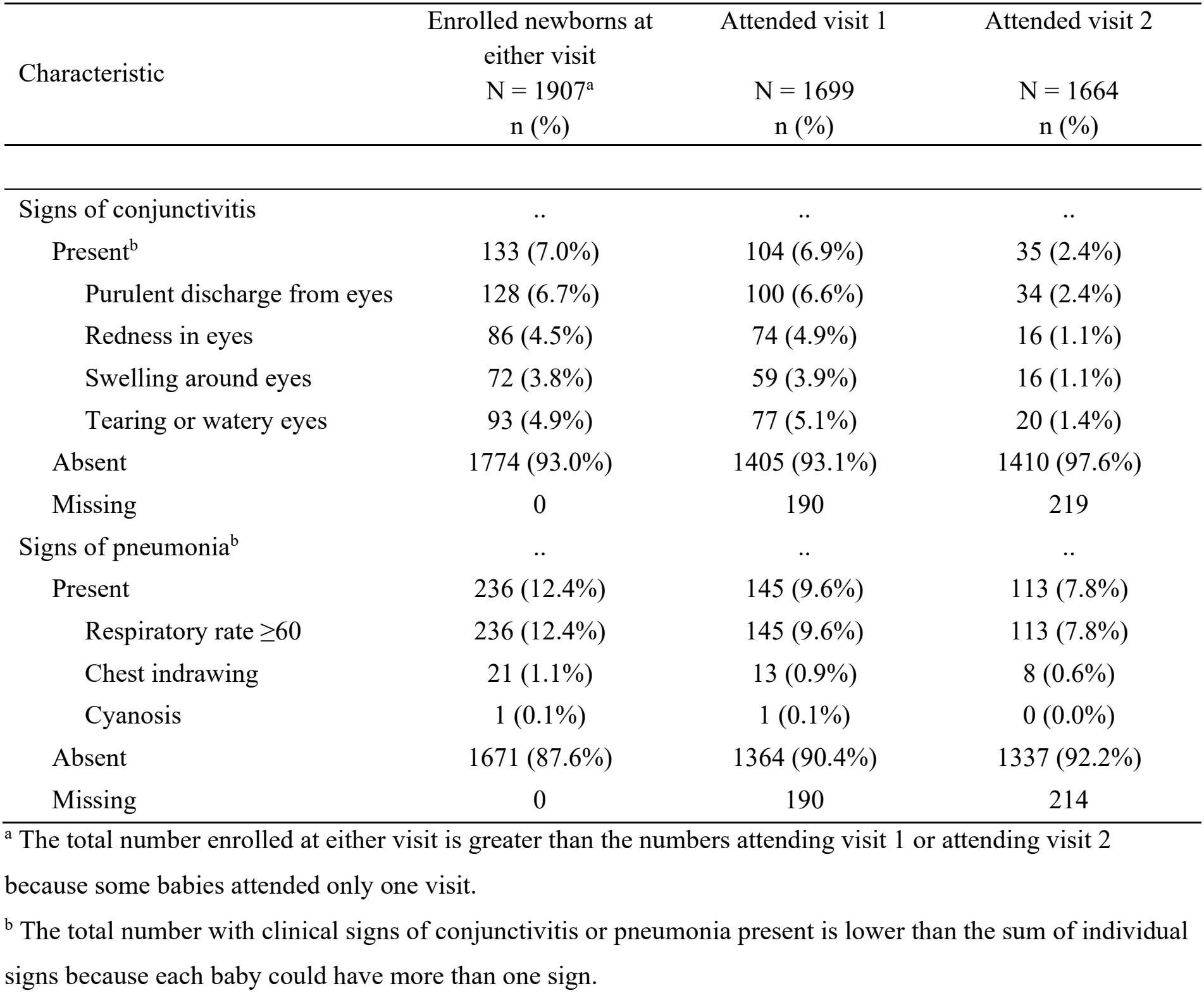
Characteristics of newborn babies at visit 1, scheduled 1–2 after birth and visit 2, scheduled 4–6 weeks after birth.

At visit 1, 1699/2055 infants (82.7%) attended. Using results from the laboratory comparator test (cobas CT/NG), *C. trachomatis* was detected on eye swabs in 14/247 (5.7%, 95% CI 3.4-9.4%) and *N. gonorrhoeae* in 5/247 (2.0%, 0.8-4.8%) newborns (Table 2). *C. trachomatis* was detected in 44/1297 (3.4%, 2.5-4.5%) nasopharyngeal swabs and *N. gonorrhoeae* in 7/1297 (0.5%, 0.3%-1.1%). At visit 2, 1664/2055 infants (81.0%) attended, with *C. trachomatis* detected in 4/47 (8.5%, 3.2-20.8%) eye swabs and in 35/1223 (2.9%, 2.1-4.0%) nasopharyngeal swabs. *N. gonorrhoeae* was not detected in any of the 47 eye swabs tested at visit 2 but was detected in 12/1223 nasopharyngeal swabs (1.0%, 0.6%-1.7%). Across visits, eye swab results were available for 167 babies without signs of conjunctivitis. Of these, *C. trachomatis* was detected in 5/167 (3.0%, 1.2%-7.0%) and *N. gonorrhoeae* was detected in 4/167 (2.4%, 0.9%-6.2%) (Table S1). No adverse events were reported.

**Table 2.** Positivity of *C. trachomatis* and *N. gonorrhoeae* in lower conjunctival and nasopharyngeal swabs, by cobas CT/NG at visit 1, scheduled 1–2 after birth and visit 2, scheduled 4–6 weeks.

| Pathogen | Swab site | Follow-up visit | n detected / n tested | Positivity<br>% (95% confidence interval) |
|---|---|---|---|---|
| *C. trachomatis* | Lower conjunctiva | Visit 1 | 14/247 | 5.7 (3.4-9.4) |
| .. | .. | Visit 2 | 4/47 | 8.5 (3.2-20.8) |
| .. | Nasopharynx | Visit 1 | 44/1297 | 3.4 (2.5-4.5) |
| .. | .. | Visit 2 | 35/1223 | 2.9 (2.1-4.0) |
| *N. gonorrhoeae* | Lower conjunctiva | Visit 1 | 5/247 | 2.0 (0.8-4.8) |
| .. | .. | Visit 2 | 0/47 | 0.0 (0.0-0.0) |
| .. | Nasopharynx | Visit 1 | 7/1297 | 0.5 (0.3-1.1) |
| .. | .. | Visit 2 | 12/1223 | 1.0 (0.6-1.7) |

At visit 1, there were 222/1699 (13.1%) paired Xpert and cobas PCR eye swab results for *C. trachomatis*, and 219 (12.9%) for *N. gonorrhoeae* (Figure 1). Paired nasopharyngeal swab results were available for 1250/1699 (73.6%) infants for *C. trachomatis* and 1246 (73.3%) for *N. gonorrhoeae*. At visit 2, 45/1664 (2.7%) babies had paired Xpert and cobas PCR test results on eye swabs. There were 1195/1664 (71.8%) paired nasopharyngeal swab results for *C. trachomatis* and 1194/1664 (71.8%) for *N. gonorrhoeae*. One paired nasal sample at visit 1 was positive for both *C. trachomatis* and *N. gonorrhoeae*. The Xpert CT/NG and cobas CT/NG results agreed for 99.7% or more of negative samples (Table 3).

**Table 3.**
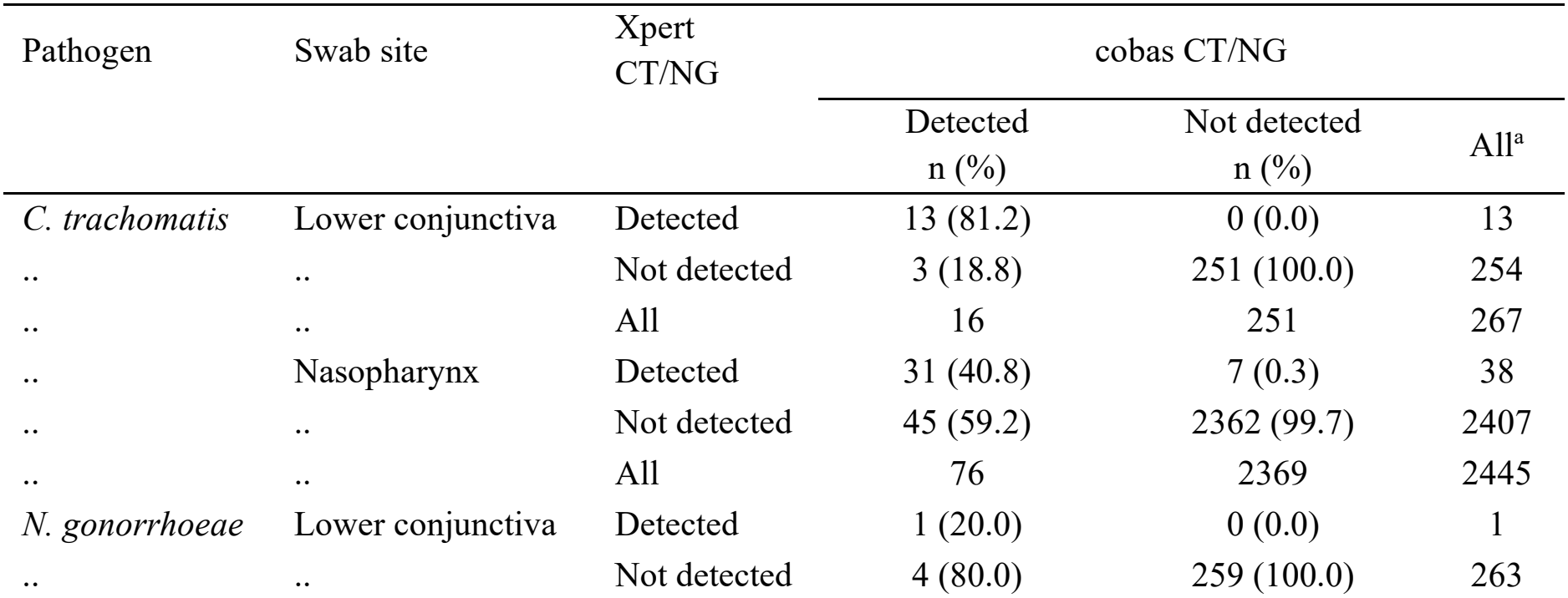
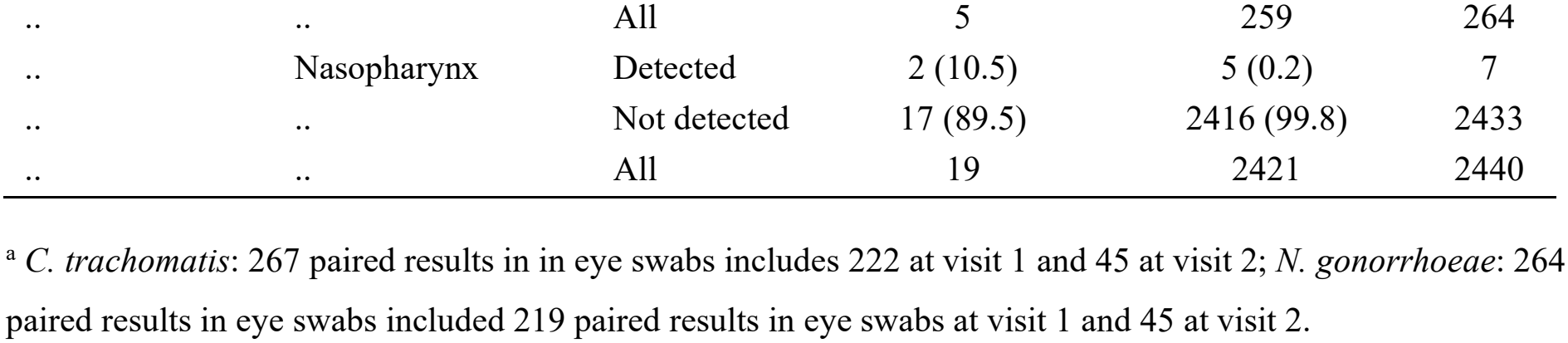
Agreement between Xpert CT/NG and cobas CT/NG detection of *C. trachomatis* and *N. gonorrhoeae* on eye and nasopharyngeal swabs taken at either visit 1 or visit 2.

| Pathogen | Swab site | Xpert CT/NG | cobas CT/NG |  |  |
|  |  |  | Detected<br>n (%) | Not detected<br>n (%) | All<sup>a</sup> |
|---|---|---|---|---|---|
| *C. trachomatis* | Lower conjunctiva | Detected | 13 (81.2) | 0 (0.0) | 13 |
| .. | .. | Not detected | 3 (18.8) | 251 (100.0) | 254 |
| .. | .. | All | 16 | 251 | 267 |
| .. | Nasopharynx | Detected | 31 (40.8) | 7 (0.3) | 38 |
| .. | .. | Not detected | 45 (59.2) | 2362 (99.7) | 2407 |
| .. | .. | All | 76 | 2369 | 2445 |
| *N. gonorrhoeae* | Lower conjunctiva | Detected | 1 (20.0) | 0 (0.0) | 1 |
| .. | .. | Not detected | 4 (80.0) | 259 (100.0) | 263 |
| .. | .. | All | 5 | 259 | 264 |
| .. | Nasopharynx | Detected | 2 (10.5) | 5 (0.2) | 7 |
| .. | .. | Not detected | 17 (89.5) | 2416 (99.8) | 2433 |
| .. | .. | All | 19 | 2421 | 2440 |

<sup>a</sup> *C. trachomatis*: 267 paired results in in eye swabs includes 222 at visit 1 and 45 at visit 2; *N. gonorrhoeae*: 264 paired results in eye swabs included 219 paired results in eye swabs at visit 1 and 45 at visit 2.

Across both visits, percent positive agreement between Xpert CT/NG and cobas CT/NG in eye swabs was estimated to be 81.2% (95% CI 53.7-94.2%) for *C. trachomatis* and 20.0% (2.1-74.3%) for *N. gonorrhoeae* (Table 4). Percent positive agreement in nasopharyngeal swabs was 40.8% (29.5-51.3%) for *C. trachomatis* and 10.5% (2.7-33.1%) for *N. gonorrhoeae*. The kappa statistic was compatible with near perfect agreement for *C. trachomatis* but only fair agreement for *N. gonorrhoeae* in eye swabs. Kappa statistics for nasopharyngeal swabs suggested moderate agreement for *C. trachomatis* but only slight agreement for *N. gonorrhoeae*.

**Table 4.** Agreement between Xpert CT/NG and cobas CT/NG detection of *C. trachomatis* and *N. gonorrhoeae* in eye and nasopharyngeal swabs.

| Pathogen | Metric | Estimate<br>% (95% confidence interval) |  |
|  |  | Lower conjunctiva | Nasopharynx |
|---|---|---|---|
| *C. trachomatis* | Percent positive agreement | 81.2 (53.7, 94.2) | 40.8 (29.5, 51.3) |
| .. | Percent negative agreement | 100.0% (98.5, 100.0) | 99.7% (99.4, 99.9) |
| .. | Cohen's kappa | 89.1% (72.8, 100.0) | 53.4 (41.4, 63.9) |
| *N. gonorrhoeae* | Percent positive agreement | 20.0% (2.1, 74.3) | 10.5% (2.7, 33.1) |
| .. | Percent negative agreement | 100.0 (98.6, 100.0) | 99.8 (99.5, 99.9) |
| .. | Cohen's kappa | 32.9 (0.0, 79.8) | 15.0% (-0.4, 34.5) |

\* Percent agreement and 95% confidence interval estimated in a logistic regression model, using robust standard errors to account for repeated measurements within infants who were tested at both study visits.

For all discordant results (Table 3), we sought archived records of cycle threshold values. Seven eye swab samples were positive by cobas CT/NG result and negative by Xpert CT/NG; three were positive for *C. trachomatis*, with cycle threshold values of 39.20, 41.06 and 41.22 (this baby had conjunctivitis). Four samples were positive for *N. gonorrhoeae*, all with cycle threshold values greater than 37 and none from babies with conjunctivitis (Table S4). For nasopharyngeal swabs, 62 results were cobas CT/NG positive and Xpert CT/NG negative; 45 for *C. trachomatis* (median cycle threshold 39.53, IQR 38.06-40.03, 3 values below 35 cycles) and 17 for *N. gonorrhoeae*, (median 39.26, IQR 38.70-39.56, 1 value below 35 cycles). Among nasopharyngeal samples (Table S5), we also found 7 negative for *C. trachomatis* by cobas CT/NG but positive by Xpert CT/NG and 5 samples negative for *N. gonorrhoeae* by cobas CT/NG but positive by Xpert CT/NG (Xpert cycle threshold values not available).

Among 91 paired CT results from babies with a clinical diagnosis of neonatal conjunctivitis, 11 had *C. trachomatis* detected by cobas CT/NG; 10 of these also had a positive Xpert CT/NG result (90.9%, 52.9%-98.9%). Among the 88 paired NG results from babies with conjunctivitis, 1 sample was positive for *N. gonorrhoeae*, which was detected by both cobas CT/NG and Xpert CT/NG (Table S2, S3). For the 164 paired CT results from babies with a clinical diagnosis of pneumonia, 6 had *C. trachomatis* detected in a nasopharyngeal swab, of which all had a positive Xpert result (Table S2, S3).

## Discussion

We compared detection of *C. trachomatis* and *N. gonorrhoeae* in conjunctival and nasopharyngeal swabs from newborns in PNG, using Xpert CT/NG and cobas CT/NG tests. Across relevant pathogens, sample types, and study visits, percent positive agreement was 81.2% or lower, percent negative agreement was 99.7% or higher. For eye swab samples with discordant results, cobas CT/NG cycle threshold values were >37. Xpert CT/NG detected 11/12 cases of conjunctivitis with either *C. trachomatis* or *N. gonorrhoeae* detected in an eye swab by cobas CT/NG and 6/6 cases of pneumonia with *C. trachomatis* detected in a nasopharyngeal swab by cobas CT/NG.

### Strengths and weaknesses of study design

A key strength of this study is the inclusion of all newborn babies born to enrolled and consenting mothers in a nested study within a randomized controlled trial across multiple clinical sites in PNG.^21,22^ We benefited from robust infrastructure, a large sample size, and low loss to follow-up. We also included samples from a broad spectrum of participants, including eye swabs from all infants with clinical signs of conjunctivitis, in accordance with clinical practice, from a sample of babies without clinical signs of conjunctivitis and nasopharyngeal swabs from all babies.^24^ Our study design had four main limitations. First, *C. trachomatis* or *N. gonorrhoeae* were detected in few swabs, affecting statistical precision.

Ocular prophylaxis at birth followed national recommendations but might have reduce the number of samples with positive results. Second, we did not record the cobas CT/NG amplification cycle threshold values when we did the study because we expected high agreement between the tests and Xpert CT/NG values from PNG could not be retrieved. We were therefore unable to compare the full distributions of values from either test. Third, we only had one laboratory NAAT as a comparator, so we did not have an infected patient standard; at the time of study design, the study team did not consider the collection of additional swabs to be acceptable for ethical and financial reasons. Fourth, although the cobas CT/NG test does not have FDA approval for use on specimens from individuals below 14 years, we did not find any study for another NAAT that would have been a more suitable comparator.

### Interpretation in the context of published literature

Our estimates of percentage agreement between the Xpert CT/NG and cobas CT/NG tests on neonatal sample types were lower than those often reported for adult genital samples.^29,30^ Reported accuracy of Xpert CT/NG on adult urogenital samples has exceeded 95% when compared with an infected patient standard in studies in both high- and middle-income countries.^31–33^ The World Health Organization has, however, reported lower estimates of sensitivity of Xpert CT/NG in multi-country field studies.^34,35^ Our estimate of percent positive agreement for detection of *C. trachomatis* in lower conjunctival swabs was also lower than that reported for upper eyelid swabs from children examined for trachoma in Tanzania.^17^ Several factors may explain these findings. First, bacterial load of *C. trachomatis* or *N. gonorrhoeae* in neonatal lower conjunctival specimens may be lower than in adult urogenital or upper eyelid swabs from older children for biological reasons, because of the small surface areas for sampling, or because of the challenges inherent to taking samples from newborns. It is possible that operator performance was sub-optimal, although research staff received initial and refresher training sessions.

The clinical relevance of more frequent detection using laboratory NAATs than with GeneXpert needs further investigation. Xpert CT/NG detected almost all cases of conjunctivitis or pneumonia in which either *C. trachomatis* or *N. gonorrhoeae* was detected by cobas CT/NG. If confirmed against an infected patient reference standard, Xpert CT/NG would have high accuracy for detection of neonatal conjunctivitis and pneumonia. The overall proportion of discordant samples was low. Most cobas CT/NG cycle threshold values in discordant samples were high, indicating low DNA loads, but 4 nasopharyngeal samples positive by cobas CT/NG had a cycle threshold <35. We could not explore these discrepancies in detail but cross-reactivity with commensal *Neisseria* species has been reported for the cobas system.^36^ We also found 12 samples positive by Xpert CT/NG and negative by cobas CT/NG, but further investigation was not possible in the absence of cycle threshold values.

### Implications for research and clinical practice

Diagnostic tests that can be used for research in settings with limited laboratory infrastructure are essential to update the epidemiology of the neonatal consequences of *C. trachomatis* and *N. gonorrhoeae* in pregnancy. In PNG, WANTAIM-neonatal found that the frequency of conjunctivitis and pneumonia and detection of *C. trachomatis* and *N. gonorrhoeae* were much lower than in a study conducted from 1991-1993.^5^ The global body of evidence still relies largely on studies conducted in the 1980s and 1990s using non-NAAT diagnostics, for which laboratory techniques are not available in some settings or which might be less accurate.^2–7^ The GeneXpert system has already been used to investigate mother-to-child transmission of *C. trachomatis* and *N. gonorrhoeae* in resource-limited settings because it is simple to use.^15,16^ In South Africa, researchers tested nasopharyngeal swabs and detected *C. trachomatis* in 23/52 (44.2%) and *N. gonorrhoeae* in 2/7 (28.6%) where the mother had a positive test result after delivery.^15^ In Botswana, 10/26 (38.5%) of infants of infected mothers had either *C. trachomatis* or *N. gonorrhoeae* in eye or nasopharyngeal swabs.^16^

Diagnostics for etiological identification of STI pathogens and for research are a global research priority.^33,37^ Further studies among infants of the performance of both Xpert CT/NG and laboratory-based NAATs, including cobas CT/NG, should be conducted in different settings. These studies should be accompanied by characterization of organism load in different neonatal specimen types, optimization of sampling techniques, and investigation of clinical relevance. Evaluations of molecular tests to detect *C. trachomatis* and *N. gonorrhoeae* in neonatal samples would strengthen knowledge about neonatal consequences of sexually transmitted infections.

## Author contributions

Author contributions: Conceptualization: ML, WSP, AJV, NL; Data Curation: LB-M, MAR, CD, HW, BDS; Formal Analysis: LB-M, CD; Funding Acquisition: LMV, ML, WSP, AJV, NL; Investigation: MAR, AM, LMV, MS, NL; Methodology: LB-M, MAR, LMV, AJV, NL; Project Administration: MAR, AM, LMV, SGB, AJV; Resources: LMV, AJV, MAR, NL; Software: LB-M, MAR, CD, HW, BDS; Supervision: LMV, MAR, SGB, ML, AJV, NL; Validation: LB-M, MAR, LMV, HW, BDS, NL; Visualization: LB-M, CD; Writing – original draft: LB-M, MAR, MS, NL; Writing – review & editing: LB-M, MAR, AM, LMV, SGB, MS, CD, HW, BDS, RG, DMW, ML, WSP, AJV, NL.

## Funding

This study was supported by the Swiss National Science Foundation (IZ07Z0_160909), the United Kingdom Joint Global Health Trials scheme (MR/N006089/1), and the Australian National Health and Medical Research Council (GNT1084429).

## Potential conflicts of interests

The Papua New Guinea Institute of Medical Research and the Kirby Institute at the University of New South Wales received subsidized test kits for research from Cepheid (Sunnyvale, CA, USA). All other authors: no potential conflicts.

## Data availability

Deidentified individual participant data that underly the results reported in this article will be made available to researchers who provide a methodologically sound proposal. Proposals should be directed to the corresponding author, and data requestors will need to sign a data access agreement.

## Use of artificial intelligence (AI)

LB-M used an AI pair programmer (GitHub Copilot) to assist in developing code used to perform statistical analyses. CD also used AI support (Gemini) for the sub-analysis of the discrepant Xpert/cobas results. LB-M and CD tested all code and reviewed it for accuracy. Two large language models (LLMs, ChatGPT and Gemini) were used to support the development of the first paper draft. LB-M provided both LLMs with a detailed paper outline and prompted them to convert the outline into prose. Text from both models were reviewed, combined and edited for accuracy and clarity.

## Acknowledgements

We thank the women who participated in the WANTAIM Trial, the families and communities who supported them and the staff who worked on the WANTAIM Trial (supplementary text 4). We acknowledge the contributions of the following members of the WANTAIM trial investigator team: Prof. Caroline Homer, Prof. John Kaldor, Assoc. Prof. Stanley Luchters, Prof. Glen Mola, Dr. Grace Kariwiga, Prof. Virginia Wiseman, Dr. Chris Morgan, Prof. Stephen Rogerson, Prof. Sepehr Tabrizi, Prof. Suzanne Garland, Prof. Rosanna Peeling, Prof. Peter Siba, Dr. John Bolnga, Dr. Leanne Robinson, Dr. Jacob Morewaya, Dr. Delly Babona, Dr. Neha Batura, Assoc. Prof. Angela Kelly-Hanku, Dr. Pamela Toliman, Mr. Wilfred Peter, Dr. Liz Peach, Ms. Lucy Au, Ms. Irene Pukai Gani. We also thank Prof. Philip H Cunningham and Mr. Andrew Kelly, St Vincent’s Hospital, Sydney, Australia, for supervision of the laboratory and for retrieval and data extraction from archived results.

## Notes

### Competing Interest Statement

Dr. Steven G. Badman works for Cepheid now, but not at the time of the research.

### Clinical Trial

ISRCTN37134032

### Clinical Protocols

https://wellcomeopenresearch.org/articles/4-53

### Author Declarations

The PNG Medical Research Advisory Committee (reference MRAC.16.24), the Institutional Review Board of the PNG Institute of Medical Research (reference IRB.1608), the Human Research Ethics Committee of the University of New South Wales Sydney (reference HREC.16708), the Research Ethics Committee of the London School of Hygiene and Tropical Medicine (reference REC.12009) and the Canton of Bern Ethics Committee (reference 2021-01209) gave ethical approval for this work.

